# MERIT: Multi-agent EHR-grounded Risk Identification and Tailored Care for Early Cognitive Decline in Primary Care

**DOI:** 10.64898/2026.11.02.26367125

**Authors:** Xinsong Du, Zhuoyang Lyu, Michael A. Libre, Matthew J. Reynolds, Donald M. Rodriguez, Zhuo E. Liu, Bill Lian, Li Zhou

**Author notes:** Equal Contribution (Xinsong Du, Zhuoyang Lyu). Co-Senior Authors (Bill Lian, Li Zhou). **Corresponding author:** Xinsong Du, Ph.D. Division of General Internal Medicine and Primary Care Department of Medicine Brigham and Women’s Hospital and Harvard Medical School 399 Revolution Drive, Somerville, MA 02145.

## Abstract

**Background:** Dementia is frequently underdiagnosed in primary care, with fewer than half of cases identified and only 8-20% detected at early stages. Our objective is to develop an Agentic AI-powered clinical decision support systems (CDSS) maintaining the patient’s virtual cognitive status and provide physicians with ready-to-use summaries and next step suggestions.

**Methods:** We developed MERIT (Multi-agent EHR-grounded Risk Identification and Tailored Care for Early Cognitive Decline in Primary Care) via participatory co-design with primary care provider. It dynamically summarizes the patient’s cognitive status based on the patient’s electronic health records (EHR) and conversation with the patient and provides clinical decision support based on it. Retrieval augmented generation (RAG) was employed by the system to retrieve dementia-related risk factors from multimodal EHR. Additionally, we used reflection Agentic AI design pattern to improve quality of AI Agent generated text. We used one PCP’s patient data to optimize the system, then used patients from another four PCPs for testing. We mainly used expert manual evaluation based on 5-point Likert-Scales. For readability of patient summary and personalized education material, besides manual evaluation, we also employed widely used Flesch Reading Ease and Flesch We-Kincaid Grade Level.

**Results:** MERIT has four modulars: 1) conversation agentic AI; 2) cognitive status maintainer; 3) personalized education provider; and 4) provider-facing agentic AI. Our evaluation focused on how MERIT can improve the PCP’s efficiency. The evaluation on the testing data demonstrates good performance. On a 5-point Likert scale, in the test set, patient virtual cognitive status summaries received average scores of 4.0 (SD 0.74) for correctness, 4.2 (SD 0.59) for completeness, 4.3 (SD 0.59) for readability, and 4.1 (SD 0.71) for clinical usefulness; clinical decision support received 3.9 (SD 0.87) for correctness, 4.3 (SD 0.66) for completeness, and 4.3 (SD 0.64) for adoptability; and the personalized education material received average ratings of 4.3 (SD 0.62) for completeness, 4.5 (SD 0.60) for readability, 4.3 (SD 0.78) for usefulness, and 4.4 (SD 0.49) for empathy. Automated readability assessment showed that patient summaries had a mean Flesch Reading Ease (FRE) score of 18.3 (SD 4.9) and a Flesch-Kincaid Grade Level (FKGL) of 13.7 (SD 0.7), consistent with college-level text, whereas personalized patient education had an FRE score of 50.1 (SD 7.1) and a FKGL of 11.7 (SD 1.5), which is high-school student understandable text.

**Conclusion:** Our developed multi-agent system MERIT can dynamically update the patient’s health and cognitive status, and provide the PCP with ready-to-use cognitive summaries and decision support with high correctness, completeness, and adoptability. By integrating our CDSS into Epic in the near future, our developed system will benefit older adults with cognitive decline and slow down the progression.

## 1. Introduction

Dementia affects more than 6 million Americans, and its prevalence is projected to increase substantially over the coming decades. Early detection is critical for enabling timely interventions and potentially slowing disease progression; however, fewer than half of affected individuals are diagnosed at an early stage.^1–4^ This diagnostic gap is partly attributable to challenges in primary care, where the earliest symptoms of cognitive decline are often first recognized. Although primary care providers (PCPs) play a central role in the early identification of dementia, timely diagnosis remains difficult because of limited consultation time and the practical constraints of existing cognitive screening tools. Widely used assessments, such as the Mini-Mental State Examination (MMSE) and Montreal Cognitive Assessment (MoCA), typically require 15-30 minutes to administer, making them difficult to incorporate into routine primary care visits. These workflow constraints, combined with the complexity of dementia assessment and the expertise required for accurate evaluation, underscore the need for automated approaches that can support efficient, scalable, and timely dementia detection.

To help close this diagnostic gap, substantial research has focused on automating the detection of cognitive decline and dementia by mining data that clinicians already generate. One line of work applies supervised machine learning directly to structured electronic health record (EHR) and administrative claims data: Nori et al. trained a gradient-boosted tree model (LightGBM) on claims and EHR features from more than five million individuals to predict incident mild cognitive impairment and dementia three to eight years before diagnosis, achieving over 80% area-under-the-curve (AUC).^5^ A complementary and increasingly active line of work targets unstructured clinical notes using NLP. Wang et al. developed a hierarchical attention-based deep learning architecture, combining a convolutional layer for local lexical patterns with a recurrent layer for sequential context, to detect evidence of cognitive decline in note sections preceding a formal MCI diagnosis; the model achieved an AUROC of 0.971–0.997 across two independent test sets, outperforming keyword search and baseline classifiers (logistic regression, random forest, SVM, XGBoost).^6^ Building on this deep-learning baseline, Du et al. subsequently benchmarked general-purpose LLMs against traditional machine learning and the deep-learning models, and found that LLMs, conventional ML, and deep learning exhibited distinct, largely non-overlapping error profiles on cognitive-decline classification, motivating ensemble strategies that combine their complementary strengths.^7^ Other NLP-based approaches have extended detection to spontaneous speech, using linguistic and acoustic feature embeddings from connected-speech tasks to distinguish early, biomarker-confirmed Alzheimer’s disease from cognitively unimpaired individuals.^8^ Collectively, these approaches highlight the potential of using AI methods to detect cognitive decline automatically, providing supports for physicians and improving the efficiency. However, existing works and systems remain largely single-encounter screening instruments: they do not actively gather missing patient information over time, maintain a longitudinal memory of a patient’s evolving risk profile, or simultaneously support both the patient and the provider throughout the diagnostic process.

Agentic AI, in which an LLM is orchestrated within an iterative reasoning-acting loop, such as the ReAct (Reasoning + Acting) framework, and given a tool-calling interface to invoke external functions, query databases, or trigger sub-agents, has recently emerged as a paradigm capable of addressing exactly these limitations.^12,13^ Unlike a single-shot LLM inference call, an agentic system maintains an explicit state (often represented as a graph, as in LangGraph-style orchestration) that persists across turns, decomposes a task into sub-goals, and routes each sub-goal to specialized agents or tools; safety mechanisms such as critic-in-the-loop self-verification and human-in-the-loop checkpoints are increasingly used to constrain agent outputs before they reach the patient or provider.^12,13^ Multi-agent architectures in particular have shown promise for improving reliability on clinical tasks through role-based specialization and cross-agent verification, and retrieval-augmented generation (RAG) over clinical guidelines and prior notes has been proposed as a grounding mechanism to reduce hallucination.^12,13^ However, recent systematic reviews and benchmarks emphasize that these architectures still require careful, task-specific evaluation rather than an assumption of automatic superiority over single-call LLM baselines, and that real-world clinical deployment and validation of agentic pipelines remains limited ^14–16^.

Agentic AI has begun to be explored in adjacent domains of longitudinal, relationship-based chronic care, such as psychiatric care,^17^ but to our knowledge it has not yet been applied to longitudinal cognitive decline and dementia identification and management in primary care. To address this gap, we developed and evaluated an agentic AI-based CDSS, comprising a provider-facing agent, which are orchestrated around a shared patient profile as inter-agent memory. Our developed system delivers actionable, longitudinally informed decision support to PCPs, significantly benefiting older adult patients.

## 2. Methods

### 2.1. System Development

We developed an agentic AI powered CDSS for early detection and monitoring of cognitive decline in primary care. Python LangGraph was used for system development. We co-designed it with a PCP (BL). The system is implemented as a single FastAPI process serving a Vue 3 single-page application, with all components, including frontend, REST API, and inference server, co-located on one machine to support fully on-premises deployment in compliance with health-data privacy requirements. Additionally, users can choose to use HIPAA-Compliant Azure OpenAI API or locally downloaded open-source LLM. For our system development, we mainly employed GPT-5.4 mini through MGB’s HIPAA-Compliant Azure OpenAI service.

#### 2.1.1. LLM Agent Configuration

LLM inference is served through a shared vLLM OpenAI-compatible endpoint, with differentiated agent behavior achieved through prompt engineering and tool bindings. We used vLLM’s Hermes parser for tool-calling, and used prefix caching to amortize the long, largely static system prompts emitted by each agent node. Retrieval augmented generation (RAG) was employed by MERIT to retrieve relevant risk factors from longitudinal EHR as well as information from clinical guidelines to provide PCPs with accurate patient summary and decision support.

### 2.2. Evaluation

#### 2.2.1. Settings and Dataset

The study was conducted at Mass General Brigham (MGB), a large integrated healthcare system in Massachusetts, which has established secure, HIPAA-compliant environments for deploying and evaluating LLMs with real EHR data. EHR Data were queried and pulled through Snowflake Enterprise Data Warehouse. Patients were selected strategically by our PCPs. Specifically, we only include older adult patients (age ≥ 65) with sufficient longitudinal histories (i.e., patients had more than 2 visits and one year history in the system). The study was approved by MGB IRB (2026P000189).

#### 2.2.2. Evaluation Metrics

We evaluated our system in terms of three aspects: 1) the performance of summarizing the patient’s record for PCP to review before and during the visit; 2) the performance of generated patient education materials; and 3) the performance of decision support suggestions. In terms of patient summary, we evaluated the correctness, completeness, readability, and usefulness using 5-point Likert-Scale. We also applied Flesch Reading Ease (FRE) and Flesch-Kincaid Grade Level (FKGL) to evaluate readability as they are widely used automated evaluation methods for readability evaluation, and can provide an estimated education level for comprehend the text.^15^ For decision support, we assessed correctness, completeness, and adoptability using 5-point Likert-Scale. Finally, for patient education, we evaluated correctness, completeness, readability, usefulness, and empathy with 5-point Likert-Scale. We also added FRE and FKGL for the readability evaluation. We reported mean and standard deviation (SD) for evaluation scores. The detailed evaluation rubric for the 5-point Likert-Scale is illustrated in the **Supplementary Material Table S1**.

#### 2.2.3. Evaluation Procedures

Our team has five physicians and each of them evaluated the agentic AI generated results for their own patients. We firstly used one PCP’s (BL) patients as the training set to optimize the system and the prompt iteratively, then used another four PCPs’ patients as the external testing set. Additionally, we summarized and comments and notes provided by PCPs during the evaluation process, highlighted strengths and areas needed improvements.

## 3. Results

### 3.1. Co-Designed System

As illustrated in **Figure 1** and **Supplementary Material Table S2**, MERIT mainly comprises four parts: 1) conversation agentic AI; 2) cognitive status maintainer, which summarizes the patient’s updated cognitive status from the patient’s EHR; 3) personalized education provider, which provides personalized education materials based on the patient’s EHR; 4) provider-facing agentic AI, which provides PCPs with patient summary and decision support. Two tools were bound to AI Agents (**Figure 2** and **Figure 3**): 1) RAG-powered EHR information retrieval and 2) RAG-powered clinical guideline search. Notably, tools were bound with a ReAct (Reasoning and Acting) design pattern to improve performance.^18,19^ Detailed Direct Acyclic Graph (DAG) of MERIT is illustrated in the **Figure 1**. Detailed prompts for every AI Agent in MERIT are illustrated in the **Supplementary Material**. Notably, our developed system can be used as a framework and extended to develop an Agentic AI CDSS for other diseases and health conditions.

**Figure 1.**
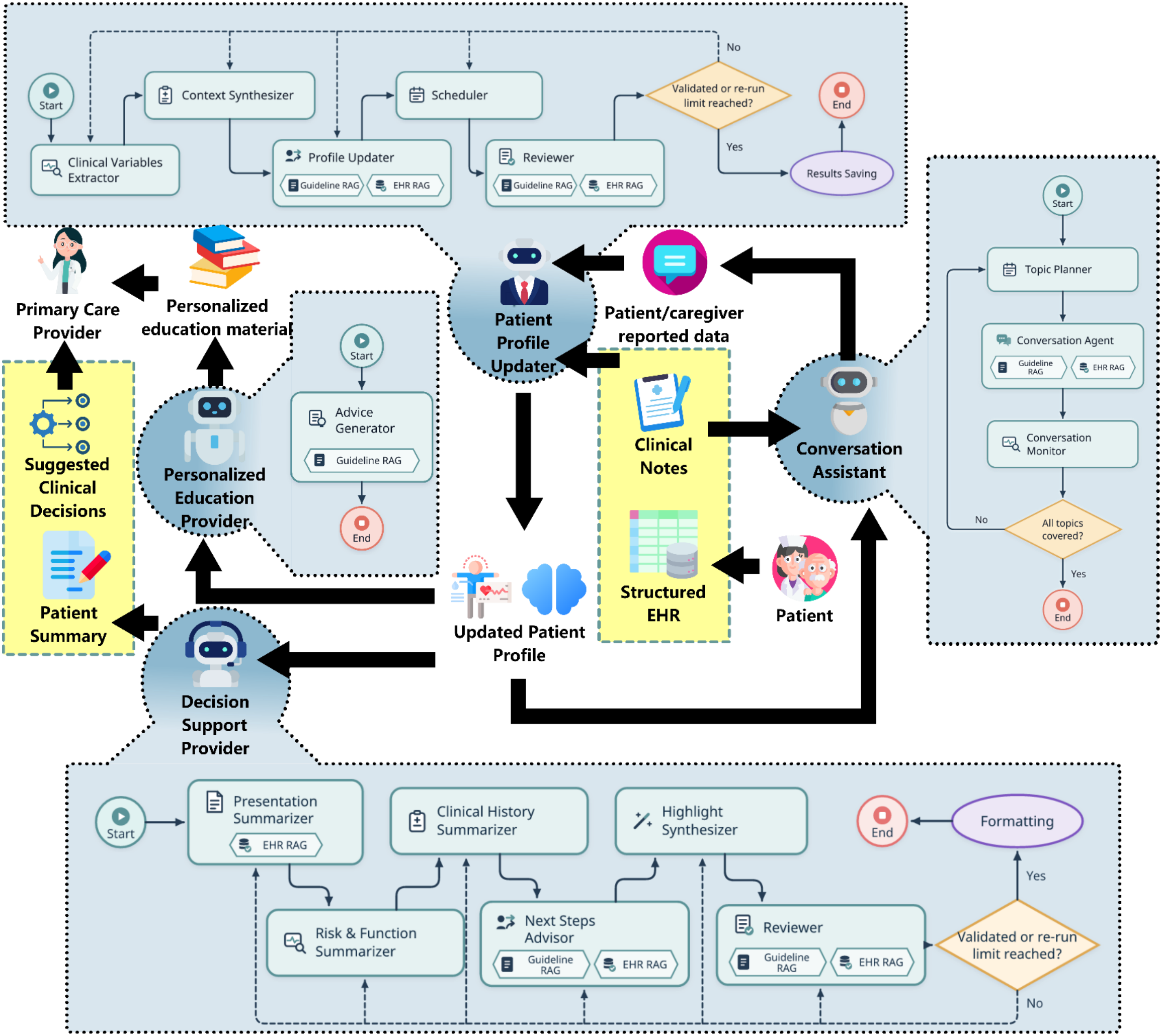
Overview of MERIT. MERIT contains four Agentic AI systems: Conversation Assistant, Patient Profile Updater, Personalized Education Provider, and Decision Support Provider. Conversation Assistant can identify missing important information from the patient’s multimodal EHR, then chat with patients to acquire this information. The patient’s reported health conditions through chatting with the Conversation Assistant, along with clinical variables and risk factors from EHR are sent to Patient Profile Updater to update the patient’s profile, which includes the patient’s updated health and cognitive status. The updated patient profile will be sent to Conversation Assistant to design and schedule the next conversation with the patient, to Personalized Education Provider to generate personalized education materials, and to Decision Support Provider to summarize the patient’s health and cognitive status and provide decision support to PCPs.

**Figure 2.**
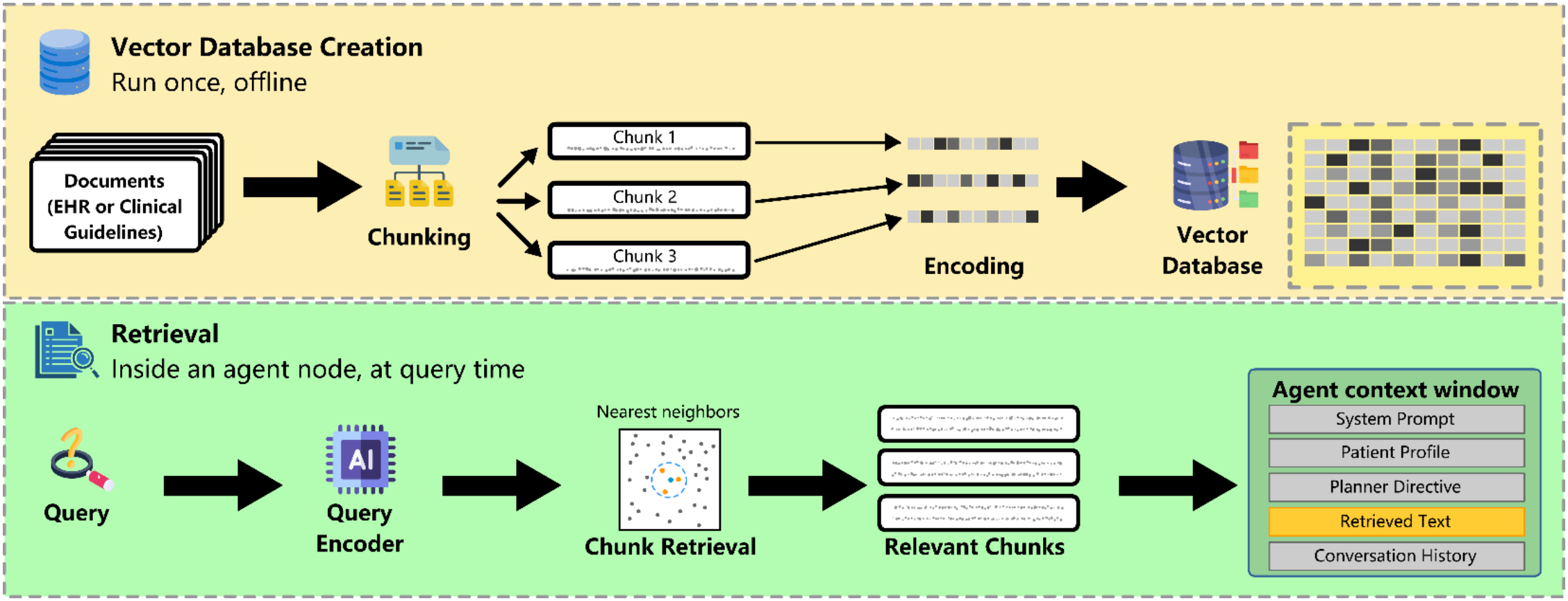
Retrieval-augmented generation (RAG) used in the EHR query tool and the guideline information retrieval tool. The RAG has two steps: 1) vector database creation and 2) retrieval. During vector database creation, the documents are split into chunks, then encoded using word embedding technique. During retrieval, the query is encoded to vectors, then the nearest neighbor method is employed to find the most similar document chunks from the vector database, which are used to ground the Agentic AI behavior.

**Figure 3.**
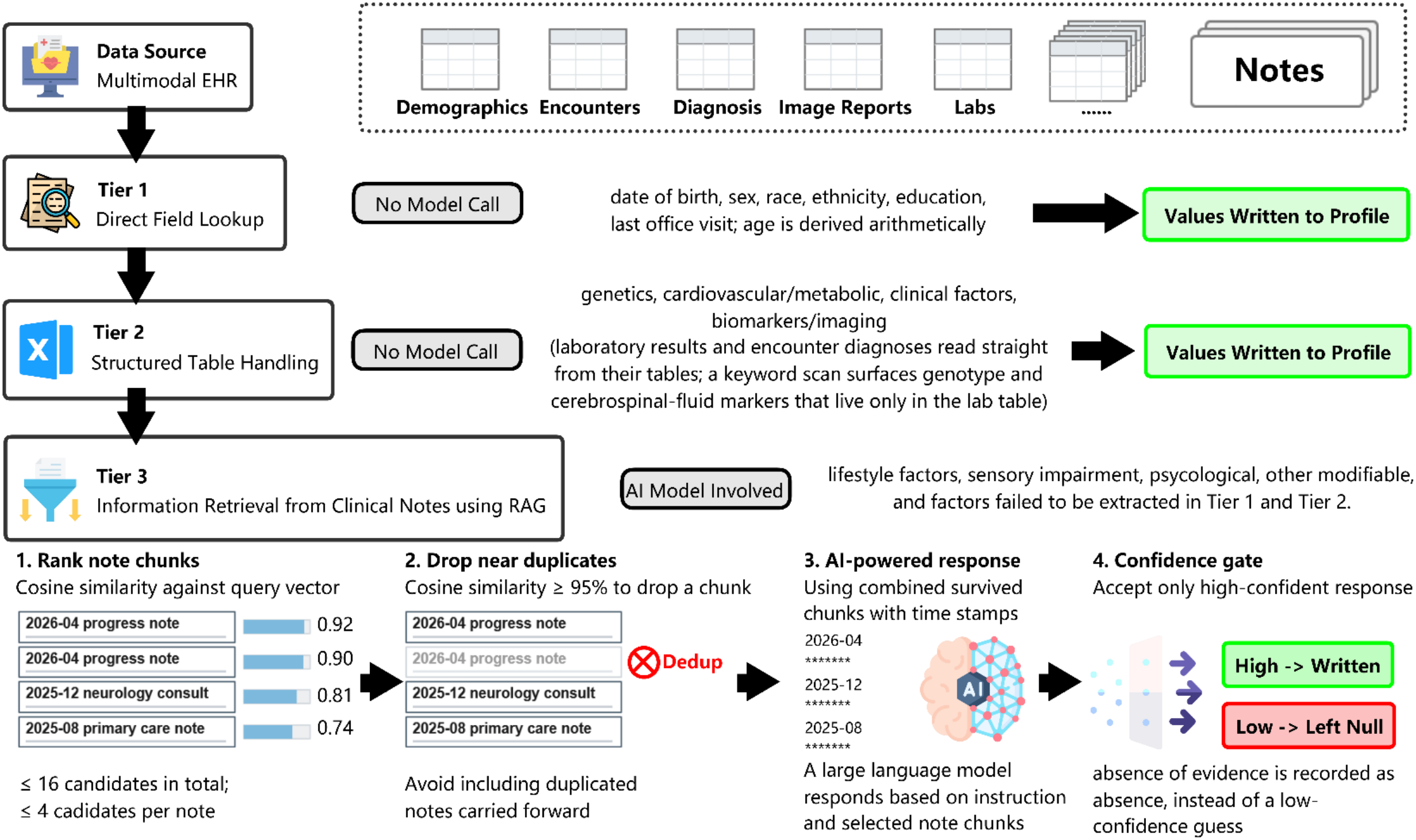
Clinical Variable Identification from Multimodal EHR. We use a three-tier approach. The first-tier extracts basic demographics information, including date of birth, age, race, ethnicity, and education. The second-tier extracts data from structured fields, including genetics, cardiovascular/metabolic, clinical factors, biomarkers/imaging. Notably, a keyword scan is also applied to obtain information like genotype and cerebrospinal-fluid markers that live only in the lab table. Tier 3 extracts information from unstructured longitudinal clinical notes with the assist of RAG. Information failed to be obtained from the first two tiers (i.e., values in the structured field is missing) and any risk factors not included in any structured field will be extracted in this final tier. Notably, the AI model also outputs a confidence value, and it only writes values with high confidence to the patient profile.

#### 3.1.1. Conversation Assistant

Conversation Agentic AI workflow contains three AI Agents: the Topic Planner, Conversation Agent, and Conversation Monitor. They are arranged in a plan-act-monitor structure. On the first turn, an entry router directs control to the Topic Planner, which inspects the patient’s profile, identifies risk factors that are not available in the EHR, and creates a prioritized topic checklist, together with a natural-language directive instructing the Conversation Agent which topic to introduce and how to phrase probe questions. The interested risk factors are listed in **Supplementary Material Table S3**, which was identified through a literature review by our PCP (BL). They include factors identified by recent Lancet Commission,^21^ Barnes-Yaffe 7-factor model,^20^ cognitive-probe domains derived from the AD8,^22^ and instrumental activities of daily living (IADL).^23^ The Conversation Agent then generates response, drawing on topic-specific example questions provided by our PCP collaborator (BL) (**Supplementary Material Table S4**) and equipped with both the Guideline RAG tool and the EHR search tool. Next, the Conversation Monitor, a lightweight evaluator that reviews the latest exchange, decides whether the conversation should continue, wrap up, or end, and passes a quality note (e.g., that the patient seems tired) back to the Topic Planner. When the conversation continues, the Topic Planner updates topic coverage before the Conversation Agent replies; once all high- and medium-priority topics are covered, the Conversation Agent closes the conversation. If the Conversation Monitor identifies a safety concern, the conversation can instead be routed to an escalation step (Section 3.4).

#### 3.1.2. Patient Profile Updater

The Patient Profile Updater runs asynchronously after every conversation session terminates (manual logout or inactivity timeout) or clinical visit, during which the patient’s EHR is updated. The Agentic AI Workflow consists of five AI Agents executed in sequence, the Factor Extractor, Context Synthesizer, Profile Updater, Scheduler, and Reviewer, followed by a final step that saves the results, with a reflection loop through which the reviewer can request re-runs.

The Factor Extractor converts longitudinal EHR and conversation sessions (if there are any) into a structured snapshot of risk factors, together with a two to four sentence summary of the session. The Context Synthesizer produces an updated free-text "additional context" paragraph and explicit "next-conversation guidelines" that are passed to the Topic Planner at the start of the next session, creating a closed feedback loop in which each session refines the next. The Profile Updater updates the patient’s health profile and cognitive status after each time the patient interacts with the Conversation Agentic AI. The Scheduler is an agent that proposes the date of the next conversation based on the patient’s updated profile.

The Reviewer checks the outputs of all upstream agents against the session transcript (conversation history), flagging unsupported or contradictory content. The reviewer then either approves the output or specifies which agents to re-run, with a rationale for each. When a re-run is requested, it starts from the earliest flagged agent, then all downstream agents are re-executed, and the outputs are reviewed again, for at most two re-runs. Once the outputs are approved or the re-run limit is reached, a “Save Results” step (1) integrates all outputs into the patient profile, (2) appends the session’s risk-factor snapshot and summary to the tracked history, and (3) records each profile field change, together with its source, in an append-only audit log (Section 3.1.4).

#### 3.1.3. Personalized Education Provider

The Personalized Education Provider contains a single-agent module, the Advice Generator, that reads the accumulated patient profile and retrieves relevant guideline text through the Guideline RAG tool before producing one to five lifestyle tips, each with a short title and a one-sentence explanation. The tips are tailored to details the patient has shared (e.g., hobbies, family, and social activities), reinforce rather than contradict the advice already documented by the patient’s clinician, and are screened against the patient’s functional status so that patients who need help with daily activities are not advised to undertake tasks requiring independence. Notably, the output is cached and regenerated only when new conversation data appears (Section 3.3).

#### 3.1.4. Decision Support Provider

The Decision Support Provider generates updated and structured patient summaries on demand for providers reviewing their patients. It consists of six agent nodes, with the same reflection loop as the Patient Profile Updater, followed by a deterministic step that formats the summary. Five specialized agents generate the summary’s different clinical sections: 1) Presentation Summarizer: it writes Presentation, a five-part summary of the patient’s cognitive status, interval clinical changes, functional status, recent evaluations, and overall impression, drawing on the conversations since the last office visit and the EHR; 2) Risk and Function Summarizer writes dementia risk factors, including currently active modifiable risk factors and relevant non-modifiable ones, such as age and family history, and functional status, such as current independence in daily activities, social context, and care team; 3) Clinical History Summarizer generates cognitive assessment (prior cognitive test results, including MoCA, MMSE, and Mini-Cog), examination (neurologic examination findings), and workup (cognition-relevant laboratory results, APOE ε4 status, and neuroimaging findings); 4) the Next Steps Advisor generates suggested next steps (three to five recommendations) for the provider to review; and 5) the Highlights Synthesizer writes highlights (the most noticeable findings synthesized across the entire summary). The Reviewer then validates all sections against the conversation data, the EHR, and the patient’s privacy preferences, and can trigger re-runs.

### 3.2. Longitudinal Patient Profile as Shared Memory

The four Agentic AI systems coordinate through a JSON document, which is MERIT’s long-term memory and stores the patient’s updated profile. The profile contains demographics, time-independent risk factors (less education, traumatic brain injury, and air-pollution exposure), Alzheimer’s disease biomarkers (APOE ε4 status, amyloid, tau, and neurodegeneration), clinical context (neurologic, psychiatric, motor, medication, family history, cognitive testing, examination, laboratory, imaging, diagnostic impression, and prior clinician advice), a longitudinal history with one snapshot of the time-dependent risk factors per conversation session, and free-text and scheduling fields (additional context, next-conversation guidelines, privacy preference, and visit and conversation dates).

Every profile update history is recorded in a log file capturing the section, field, value, source agent or conversation ID, and natural-language rationale. This data provenance record is intended to support clinical governance and post-hoc review and evaluation.

### 3.3. Persistence and Caching

Structured records (user accounts, conversation metadata, and the saved state of each conversation) are stored in a SQLite database, and per-patient documents (profile, summaries, advice, and audit log) are stored as JSON files. To avoid redundant LLM calls, the patient summary and the personalized education material are cached and regenerated only when newer conversation data exists, and the Clinical History Snapshot is reused when its EHR inputs have not changed since the previous briefing.

### 3.4. Retrieval Tools

Two retrieval tools ground the agents’ outputs in external knowledge, which retrieves relevant information from EHR and clinical guidelines separately with the assist of RAG (**Figure 2)**. They are bound only to the agent nodes as indicated in **Figures 1** and **Supplementary Material Table S2**; the agent decides when to call a tool and formulates its own query, guided by the tool description (see Prompt S21 in the **Supplementary Material**).

The Guideline retrieval tool searches a knowledge base built from four clinical guidance documents, which include the executive summary of recommendations for primary care and the companion summary of validated clinical assessment instruments from the Alzheimer’s Association clinical practice guideline,^5,6^ the Alzheimer’s Association Dementia Care Practice Recommendations,^7^ and the American Psychological Association Guidelines for the Evaluation of Dementia and Age-Related Cognitive Change.^8^ The documents were split into chunks with up to 512 tokens each of them. We set the overlapping size 50 tokens. We employed the MedCPT article encoder^9^. When querying, the query is embedded with the MedCPT, and the three most similar chunks are returned with their source.

The EHR query tool (**Figure 3**) retrieves information from the patient’s own record, including both structured EHR and clinical notes. The tool first extracts clinical variables from structured EHR, then searches clinical notes for variables failed to be extracted in structured EHR and the ones that are not included in structured EHR. Clinical notes and imaging reports are split into overlapping chunks, and each chunk includes 256 tokens. We employed the BGE-large-en-v1.5 model for embedding^10^. The query returns the most similar chunks, with at most four from any single note so that results span multiple encounters, together with matching entries from the encounter diagnoses and problem list and, for laboratory-related queries, a summary of abnormal laboratory results. The same note index supports the baseline profile initialization described in Section 3.1.4.

### 3.5. Safety and Human Oversight

Several safeguards were employed. The prompts limit each agent’s scope. Specifically, the Conversation Agent is instructed not to present itself as a clinician, not to recommend specific products or services, and to verify medical facts with the Guideline RAG tool. Every extraction and summarization contains a reflection loop to further avoid content not supported by its sources. Outputs are grounded in retrieved guideline passages and the patient’s EHR (Section 3.3). The Conversation Monitor and the Reviewers in Patient Profile Updater and Decision Support provider independently check the outputs of other agents, and they can trigger re-runs to enhance the output quality. Finally, human-in-the-loop was employed, as personalized education material, patient summaries, and next step suggestions are provided to PCPs as decision support, they need to be reviewed by PCPs before discussing with patients.

### 3.6. Implementation

As illustrated in **Figure 4**, without MERIT, PCPs manually review the chart for risk factors before the visit, spend limited visit time on discussion and cognitive testing, and write clinical summaries and make decisions afterward, which adds to documentation burden and cognitive overload. With MERIT, PCPs review automatically extracted risk factors beforehand, hold a focused discussion guided by a MERIT-generated cognitive summary and personalized educational material, and afterward review, edit, and approve MERIT-drafted clinical notes and guideline-grounded recommended decisions, with the PCP remaining the decision maker.

**Figure 4.**
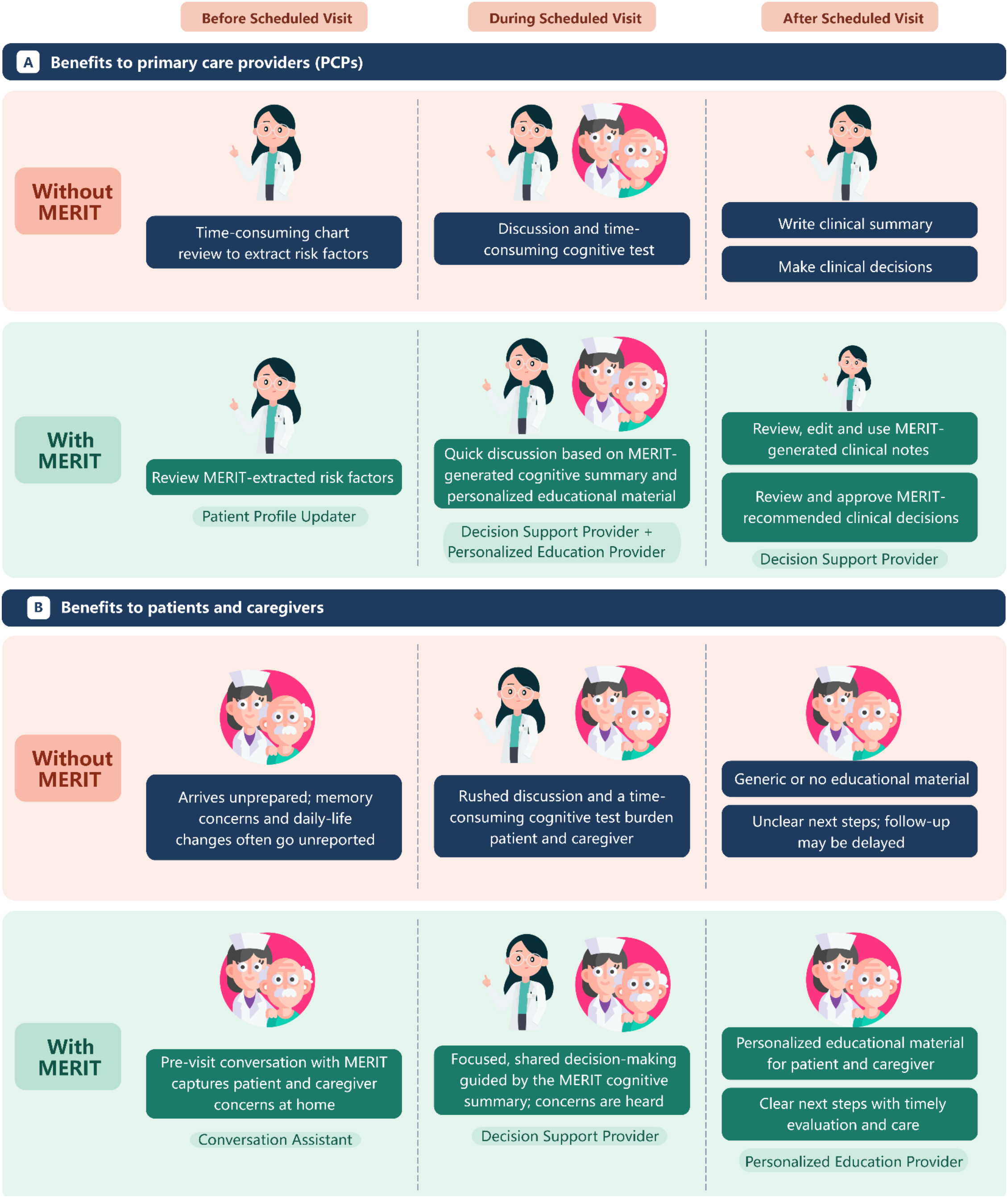
MERIT benefits PCPs and patients. (A) MERIT reduces PCP chart-review and documentation burden by pre-extracting risk factors and drafting clinical notes and recommendations for PCP review and approval. (B) MERIT supports patients and caregivers through pre-visit conversations, long-term monitoring, personalized education, and clear follow-up, enabling timely and early detection of cognitive decline.

For patients and caregivers, MERIT’s pre-visit conversation captures concerns that might otherwise go unreported and brings longitudinal, evidence-based information into the visit, rather than the single time point that a time-limited visit can assess. This supports timely, earlier detection of cognitive decline, more engaged shared decision-making, personalized education, and clearer next steps and follow-up.

### 3.7. Evaluation

Our evaluation focuses on the provider-facing part, which provides patient education materials, patient summary, and clinical decision support purely based on the patient’s EHR without involving any patient conversation. As illustrated in **Supplementary Table S5**, during evaluation we included 100 patients in total with 30 of them belonging to one PCP (BL) as the training set, which was used for prompt tuning and LLM optimization, and 70 of them belonging to five PCPs (BL, MAL, MJR, DMR, ZEL) as the test set.

The expert evaluation for patient summarization, patient education, and decision support is shown in **Figure 5**. MERIT output received high ratings in both the training and test sets, with slightly lower scores in the test set, which is expected because the system was optimized on the training set and may be mildly overfitted to it. For patient summaries, mean ratings in the training set were 4.63 (SD 0.49) for correctness, 4.50 (SD 0.57) for completeness, 4.93 (SD 0.25) for readability, and 4.93 (SD 0.25) for usefulness; corresponding test-set ratings were 4.02 (SD 0.74), 4.18 (SD 0.59), 4.33 (SD 0.59), and 4.14 (SD 0.71). Decision support was rated 4.70 (SD 0.47) for correctness, completeness, and adoptability in the training set, and 3.93 (SD 0.87), 4.25 (SD 0.66), and 4.26 (SD 0.64), respectively, in the test set. For personalized patient education, training-set ratings were 4.30 (SD 0.47) for completeness, 5.00 (SD 0.00) for readability, 4.77 (SD 0.43) for usefulness, and 4.77 (SD 0.43) for empathy, compared with 4.25 (SD 0.62), 4.52 (SD 0.60), 4.31 (SD 0.78), and 4.37 (SD 0.49) in the test set. Ratings were numerically lower in the test set for most dimensions, with the largest decline for decision support correctness (4.70 to 3.93), whereas patient education completeness remained stable (4.30 vs 4.25). Automated readability metrics were consistent across the two sets. Patient summaries had an FRE of 18.31 (SD 4.46) in the training set and 18.26 (SD 4.88) in the test set, with FKGL of 13.82 (SD 0.61) and 13.71 (SD 0.66), corresponding to college-level text. Patient education was easier to read, with an FRE of 50.80 (SD 6.44) and 50.13 (SD 7.06) and an FKGL of 11.57 (SD 1.28) and 11.74 (SD 1.48) in the training and test sets, respectively, corresponding to approximately an 11th- to 12th-grade level.

**Figure 5.**
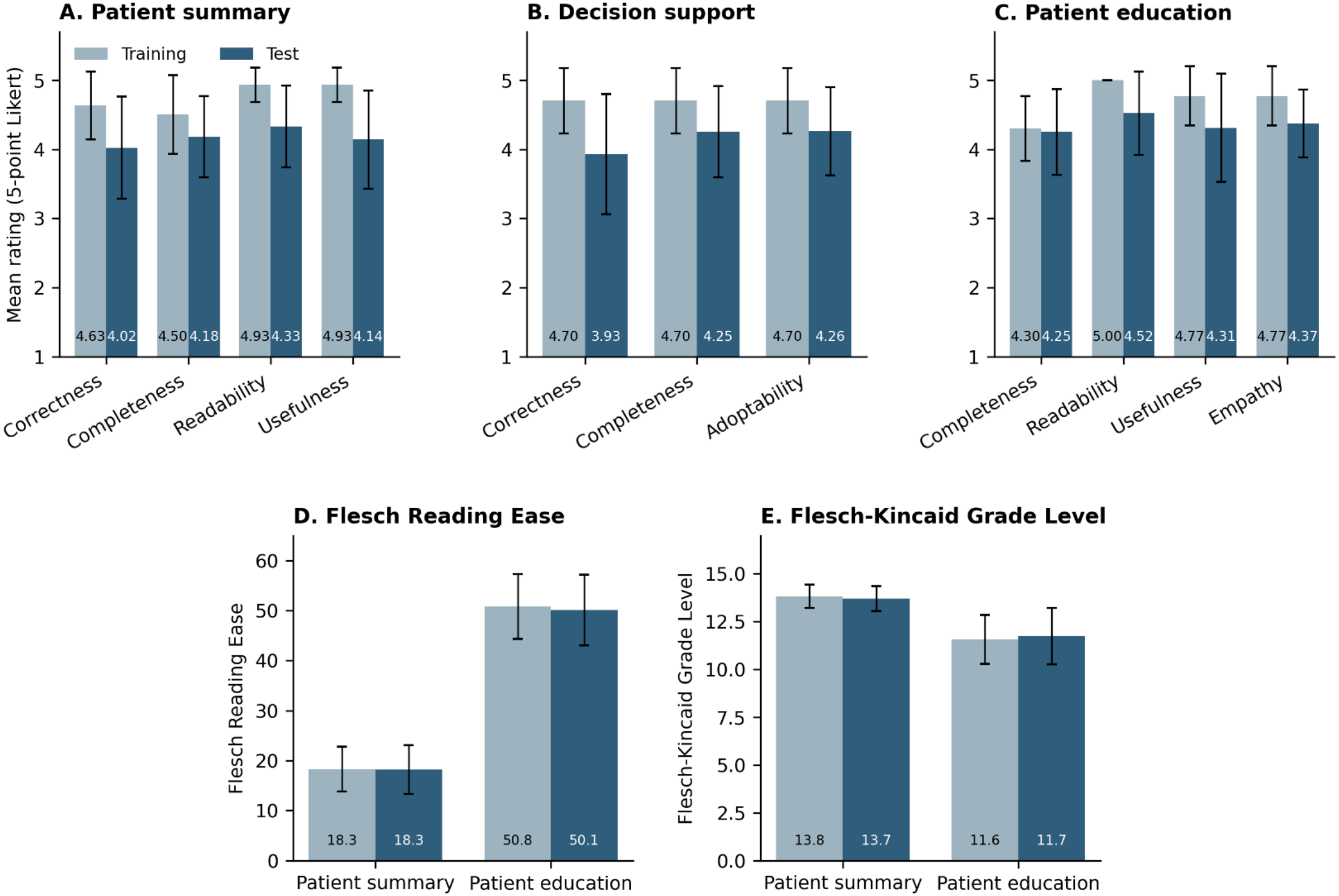
Evaluation results (mean and standard deviation of scores) for generated content. X-axis represents evaluation metrics; y-axis stands for detailed scores. For each score, the left bar represents the performance on the training data (BL’s patients) while the right bar represents the performance on the test data (patients from MAL, MJR, DMR, ZEL).

PCPs identified the patient-facing recommendations (i.e., patient personalized advice) as the main strength of MERIT, describing them as easy to understand, useful, empathetic, and clinically grounded, and noting that they were personalized to details patients had shared, such as activities, family members, and pets. Decision support was considered specific and actionable, although occasionally incomplete. The PCPs also identified several areas for improvement. First, the system sometimes misinterpreted acute or remote events as current problems, for example by listing old or short-term medications (such as perioperative sedatives or brief opioid courses) as risk factors, or by referring to resolved injuries, while failing to incorporate chronic progressive conditions. Second, the summaries relied heavily on detailed templated notes (e.g., nursing, therapy, and social work notes from hospitalizations), which may not reflect a patient’s baseline status. Third, some studies (e.g., HbA1c, vitamin B12, TSH) were reported as "not available" even though they had been obtained, and some of the available results were not expected to need repeating in a stable patient. Fourth, nontraditional terminology was sometimes missed, such as stroke risk documented under "septic emboli to brain." Finally, PCPs noted that MoCA or Mini-Cog was recommended for nearly all patients, including those with no evidence of cognitive impairment or minimal risk factors, and observed that guideline recommendations on screening of asymptomatic older adults vary. In their overall observations, PCPs felt that MERIT was most useful for patients with obvious neurocognitive decline and well-documented charts, and that it appropriately highlighted low-risk status in patients at low risk of dementia. They considered the greatest potential value to be for patients with subtle cognitive decline or modifiable risk factors, while noting that improving accuracy and the use of clinical context would increase its utility in practice.

## 4. Discussion

In this study, we developed an Agentic AI-powered CDSS named MERIT, to support longitudinal cognitive monitoring and dementia-related care in primary care. Notably, MERIT was co-designed with PCPs. MERIT contains four core modulars: a patient conversation module, a patient personalized education model, a virtual cognitive status maintainer, and a provider-facing decision support module. We optimized the system using one PCP’s patient, then four PCPs evaluated the system with their own patients, with favorable ratings for the clinical adoptability of its decision support recommendations and the perceived usefulness and readability of its personalized. Importantly, MERIT has the potential to complement conventional cognitive screening by providing longitudinal, EHR-informed assessments and personalized guidance outside routine office visits, potentially reducing the burden of cognitive evaluation in primary care.

A key challenge in employing LLM-powered agents is the inherent risk of hallucination, where the agent generates plausible yet inaccurate information. This is caused by the stochastic nature of LLMs and raises the debate on whether LLMs truly reason or just memorize, with evidence from both sides.^25,26^ In clinical applications, these limitations raise important concerns regarding the accuracy, reliability, and safety of AI-generated recommendations. MERIT leverages RAG to check clinical guidelines and employes a reflection design pattern to mitigate hallucinations. Additionally, prompts of every LLM agent in MERIT were optimized using training data and through discussions with PCP.

The modular design of MERIT facilitates its future integration into Epic system. Its patient-facing agent, provider-facing agent, and virtual cognitive status maintainer are decoupled components, so each can be connected to the EHR separately without redesigning the whole system. Notably, integration of LLM-based tools into Epic is also already feasible in practice: LLM-generated draft replies to patient portal messages have been deployed within the Epic inbox and were adopted by clinicians.^27^ However, successful deployment of MERIT will require additional evaluation of interoperability, data security, clinical workflow integration, and patient and clinician acceptance.

Our study has several strengths. First, MERIT was co-designed by biomedical informaticians and PCPs, incorporating clinical expertise and practical considerations relevant to primary care workflows and patient needs. Second, five PCPs contributed to system development and evaluation, with patient data from one PCP used for system optimization and data from four additional PCPs used for independent testing. Third, MERIT maintains a longitudinal virtual cognitive status that integrates information extracted from the EHR with additional information obtained through patient or caregiver interactions. Notably, MERIT dynamically generates targeted questions to address missing information related to dementia risk factors, cognitive function, and functional status identified in the EHR. Fourth, MERIT integrates three complementary functions: (1) generating personalized patient education materials rated favorably for completeness, readability, and usefulness; (2) producing structured cognitive status summaries that may facilitate clinical documentation and assessment; and (3) providing clinical decision support recommendations with favorable expert-rated adoptability. Finally, MERIT is designed to support participation by both patients and caregivers, potentially improving accessibility for older adults who have limited digital literacy or difficulty using digital health technologies independently.

Our study also has several limitations. First, the system was evaluated by PCPs using patient EHR data, without direct evaluation by patients or caregivers. Therefore, the usability, acceptability, and effectiveness of its patient-facing functions in real-world settings remain unknown. Second, MERIT requires further refinement, as PCP reviewers identified recurring errors in the interpretation and synthesis of clinical information. These included difficulties distinguishing historical or transient conditions from ongoing clinical problems and appropriately contextualizing medications, functional limitations, and comorbidities. Such errors highlight the challenges of interpreting longitudinal EHR data and the importance of temporal reasoning and clinical context in AI-generated assessments. Third, the evaluation included EHR data from only 92 patients, limiting the generalizability of our findings. Furthermore, the study relied primarily on subjective expert ratings rather than prospective measures of diagnostic accuracy, clinical outcomes, or workflow efficiency. Although expert reviewers rated the readability of patient education materials favorably, automated readability assessments indicated relatively high reading complexity, suggesting a need for further optimization for patients with varying health literacy levels. Future work will focus on integrating MERIT into Epic, improving its clinical accuracy and readability, and conducting prospective evaluations involving patients, caregivers, and a broader group of clinicians. These studies will assess usability, clinical effectiveness, workflow impact, and the system’s ability to support longitudinal cognitive monitoring in routine primary care.

## 5. Conclusion

In this study, we developed an Agentic AI-powered CDSS, MERIT, through collaboration between biomedical informaticians and primary care clinicians. MERIT integrates cognitive decline-related risk factors, cognitive and functional information extracted from EHRs, and additional patient- or caregiver-reported information to construct and maintain a longitudinal patient profile. Based on this representation, MERIT generates personalized patient education materials and provides PCPs with structured health and cognitive summaries, as well as guideline-informed clinical recommendations. Expert evaluations demonstrated favorable ratings for the accuracy, completeness, usefulness, and clinical adoptability of its outputs, supporting the feasibility of this approach. Notably, our framework can be extended to develop Agentic AI-powered CDSS for other diseases and health conditions. Future integration into Epic and prospective evaluation involving patients, caregivers, and clinicians will be essential to establish its clinical effectiveness, usability, and potential to improve early identification and management of cognitive decline in primary care.

## Data Availability

All data produced in the present study are available upon reasonable request to the authors.

## Acknowledgement

This study was funded by NIH-NIA R01AG080429 and Screening Technologies in Primary Care Innovation Fund (PCIF).

